# Cardiometabolic health among women living with and without HIV during pregnancy and 5-8 years postpartum: findings from a prospective birth cohort in South Africa

**DOI:** 10.64898/2026.12.21.26371155

**Authors:** Jennifer A. Pellowski, Angela M. Bengtson, Stephen T. McGarvey, Maresa Botha, Lesley Workman, Tiffany Burd, Dan J Stein, Toby Mansell, David Burgner, Heather J. Zar

## Abstract

**Introduction:** Globally, people living with HIV are at greater risk of cardiometabolic diseases (CMD) compared to those who are HIV negative. Some evidence suggests differential CMD risks during pregnancy by HIV and antiretroviral therapy (ART) status. There is a dearth of literature examining women’s CMD risk into the postpartum period, limiting our understanding of the continued impact of HIV/ART on CMD risk beyond pregnancy. This study investigated CMD risk during pregnancy and at 5-8 years postpartum by HIV/ART status.

**Methods:** Mothers were recruited during pregnancy at public antenatal clinics as part of the Drakenstein Child Health Study, a longitudinal birth cohort study in a peri-urban area with low socioeconomic communities in the Western Cape, South Africa. A random sample of women were included and evaluated for cardiometabolic outcomes at 5-8 years postpartum, including anthropometry, body composition, blood pressure, fasting plasma glucose, HbA1c, lipids (triglycerides, total cholesterol, HDL, LDL), and insulin resistance using Homeostatic Model Assessment of Insulin Resistance (HOMA-IR). Lipids were also assayed from stored blood samples from 20-28 weeks of pregnancy. Multivariable linear and log-binomial regression models were used to estimate associations between HIV/ART status and CMD risk during pregnancy and 5-8 years postpartum, controlling for sociodemographic and behavioral factors.

**Results:** We included 257 women (median age 28 years) of whom 160 (62.3%) were HIV negative and 97 living with HIV (with 99% on ART during pregnancy). Overall, there were high levels of overweight (22%), obesity (59%), hypertension (24%), insulin resistance (16%), and dyslipidemia (74%) postpartum. Women living with HIV had lower total cholesterol and lower LDL cholesterol compared to HIV negative mothers during pregnancy, but these differences did not persist postpartum . HIV negative mothers postpartum had significantly larger waist circumferences in adjusted analyses, compared to mothers living with HIV.

**Conclusions:** There were concerningly high rates of CMD risk amongst all women in pregnancy and several years postpartum, with only a few small differences by HIV/ART status in this LMIC setting. Longitudinal studies are needed to understand mechanisms, identify modifiable factors and assess future impact on women as CMD risks compound with age and lifestyle factors.

## Introduction

Globally, individuals living with HIV are at greater risk of cardiometabolic diseases (CMD) compared to individuals who are HIV negative, due to HIV-related viremia, immune dysregulation, and chronic inflammation.^1,2^ These risks are particularly concerning in sub-Saharan Africa (SSA) where two-thirds of the 39 million people living with HIV in the world reside.^3^ The disability-adjusted life years for HIV-associated cardiovascular disease (CVD) more than tripled in SSA between 1990 and 2015^4^ and metabolic diseases (especially obesity) have risen steadily over the last two decades.^5,6^ With the increasing availability of antiretroviral therapy (ART) and subsequent aging of this population, cardiometabolic diseases among people living with HIV will continue to be a major public health issue.^7–9^

Cardiometabolic biomarkers (e.g. lipid panels) and clinical markers (e.g. body mass index [BMI], blood pressure) provide low-cost assessments of CMD risk. A meta-analysis of studies conducted in SSA found varying associations between HIV infection and CMD risk parameters including higher triglycerides, as well as lower high-density lipoprotein (HDL), lower body mass index (BMI) and lower systolic and diastolic blood pressures among people living with HIV.^10^ However, there is an important influence of ART, such that, among individuals living with HIV, ART use is associated with higher low-density lipoprotein (LDL) and HDL and lower glycated hemoglobin HbA1c.^10^ Additionally, a meta-analysis of studies in SSA found high prevalences of hypercholesterolemia (21.3%), metabolic syndrome (23.9%) and hypertension (20.1%) and low prevalence of Type 2 diabetes (5.4%) among people living with HIV.^11^ Major limitations of these studies include a lack of attention to potential sex differences, lack of studies among young adult populations, and limited longitudinal studies, constraining both understanding of the trajectories of cardiometabolic risk across the lifespan and opportunities for earlier prevention.^10,11^

Among women living with HIV in high income countries, the risk of CVD events is estimated to be 2-4 times higher than women who are not living with HIV.^12,13^ These risks are comparable to CVD incidence among men living with HIV, despite evidence among general populations finding higher lifetime risk for CVD among males.^14,15^ Increased risk for CMD among women living with HIV compared to women without HIV arises from the HIV infection itself and also from traditional and emerging CMD risk factors, including tobacco smoking, hypertension, and dyslipidemia.^12,16–18^ Especially in the US and other high income countries, women living with HIV have higher rates of known CMD risk factors including cigarette smoking, drug use, and alcohol use, compared to women who are not living with HIV.^19^ There is a dearth of data from low- and middle-income countries (LMICs) where generalized HIV epidemics and low socio-economic status create circumstances that may make women more vulnerable to adverse outcomes. Thus, investigation among women living with HIV in SSA is warranted, particularly given that girls and women account for 66% of all new infections in this region.^20^

Relevant to CMD risk among women, there is an emerging body of literature specific to the pregnancy period.^21^ Previous studies suggest that there is increased dyslipidemia among women living with HIV on continuous ART compared to women only using antiretroviral drugs to prevent mother to child transmission (PMTCT) during antenatal care.^22^ Several studies have also found that HIV and ART treatment may increase odds of pregnancy-associated hypertension,^23–25^ while other studies have not found this association.^26,27^ A meta-analysis also found that serum lipids are increased in pregnancy among women who were on ART at conception,^28^ however, there is very little literature comparing lipid profiles between HIV negative women and women living with HIV. ^29^ There is also a dearth of literature examining women’s CMD risk in pregnancy through postpartum, limiting our understanding of the continued impact of HIV status/ART on cardiometabolic functioning during and beyond pregnancy.

To address these gaps, we investigated the associations between HIV status/ART and cardiometabolic outcomes during pregnancy and at 5-8 years postpartum among mothers enrolled in a South African birth cohort.

## Methods

### Study population and design

We investigated cardiometabolic outcomes among mothers enrolled in the Drakenstein Child Health Study (DCHS) during pregnancy and followed for 5-8 years postpartum. The DCHS, a longitudinal birth cohort study based in a peri-urban area of South Africa, has been described in detail elsewhere.^30,31^ Participants were recruited from two public-sector primary health care clinics in low socioeconomic communities, TC Newman and Mbekweni. Pregnant women were eligible to participate if they met the following criteria: 1) 18 years of age or older, 2) 20-28 weeks’ gestation, and 3) did not have plans to leave the study area for at least 1 year. During pregnancy, participants completed a battery of psychosocial assessments and clinical evaluations, including providing blood samples that were then stored.^32^ Data was collected on birth outcomes and mother and child pairs continue to be followed, completing annual assessments.

For this cardiometabolic sub-study, random sample of mothers and children were recruited for the cardiometabolic sub-study from the Mbekweni clinic only, due to higher prevalence of HIV in that community.^32^ A. At the annual study visits from September 2020 through June 2021, when children were aged 5-8 years, and mothers were invited to join the cardiometabolic substudy. All study procedures were approved by the University of Cape Town Faculty of Health Sciences Human Research Ethics Committee (401/2009) and the Western Cape Provincial Health Research Committee. Mothers provided informed consent at enrollment which was renewed annually; children provided assent from 7 years of age.

### Measures

#### Sociodemographics and food insecurity

Sociodemographic information was collected during pregnancy (28-32 weeks’ gestation) and at the cardiometabolic visit, including maternal age and monthly household income. Household food insecurity was also assessed using an adapted version of the USDA Household Food Security Scale – Short Form.^33,34^ An affirmative response to two or more items was coded as perceived household food insecurity.^35^

### Psychosocial and behavioral covariates

All psychosocial assessments were available in English, isiXhosa, and Afrikaans and participants chose their preferred language. Assessments were completed verbally in a private space with a trained research assistant using REDCap.^36,37^ Psychosocial covariates were collected during pregnancy (28-32 weeks’ gestation) and annually postpartum; the psychosocial assessment that occurred closest but prior to the cardiometabolic study visit assessment was used for each participant.

To assess maternal depressive symptoms, the Beck Depression Inventory (BDI-II) was used.^38^ A cut-off score of greater than or equal to 20 was used to indicate moderate/severe depressive symptoms.^39^ The Self-Reporting Questionnaire (SRQ-20) was used to measure maternal psychological distress. ^40^ A threshold of greater than or equal to 8 was used to indicate high risk of psychological distress.^41^ The Alcohol, Smoking, and Substance Involvement Screening Test (ASSIST) was used to assess maternal self-reported tobacco and alcohol use during the three months prior to the assessment. Scores were dichotomized into “any use” or “no use” of each substance. Maternal physical activity was assessed at the cardiometabolic visit, using the International Physical Activity Questionnaire (IPAQ) which has been validated in South Africa.^42^ Physical activity scores were calculated using METS (metabolic equivalent of task) and then categorized as meeting or not meeting the recommendation of 600 or more METS per week.^42,43^

### HIV treatment adherence and care

HIV status in pregnancy was determined through routine HIV testing of pregnant women per Western Cape Guidelines.^44^ Among pregnant women living with HIV, viral load and CD4 T-cell counts during pregnancy were collected through clinic folder review and from the online National Health Laboratory Service (NHLS) system. In instances where there was more than one test result, the result closest to the time of birth was used. ART regimen type and time of ART initation (pre-pregnancy vs. during pregnancy) was determined through clinic and pharmacy records. HIV status at postpartum cardiometabolic visit was collected via self-report and through the NHLS system.

### Body composition and cardiometabolic outcomes

Anthropometry and body composition measures were collected at the cardiometabolic study visit. Weight, BMI (kg/m^2^) and body fat percentage, were collected using the Tanita MC-780 body composition analyser. BMI was then categorized using World Health Organization cut-off points for overweight and obesity.^45^ Waist circumference (cm) was collected using a flexible measuring tape at the level of the umbilicus.

Blood pressure (BP) was measured during pregnancy and at the cardiometabolic visit. Two measures were taken seated and after a period of rest, using the EDAN M3A electronic vital signs monitor with an appropriately sized cuff on the right arm. BP was collected a third time if the first two measures differed by more than 5 mmHg. BP measures were averaged using all available measures for a participant; systolic blood pressure (SBP) and diastolic blood pressure (DBP) were utilized continuously as well as categorized into normal/elevated (SBP <130 and DBP <80 mm Hg) and Hypertension (SBP ≥130 or DBP ≥80 mm Hg).^46^

A lipid panel assay was conducted using stored blood samples from pregnancy (unfasted) and at the postpartum cardiometabolic visit (fasted). Total cholesterol, LDL cholesterol, HDL cholesterol, and triglycerides were evaluated as continuous outcome variables (mmol/L). These were then categorized as normal or abnormal levels (total cholesterol <5.17 mmol/L as “normal”; LDL <2.56 mmol/L as “normal”; HDL >1.52 mmol/L as “normal”, and triglycerides <5.6 mmol/L as “normal”.^47^

Dyslipidemia was noted when participants had one or more abnormal (“elevated”) lipid level.^48^ For the cardiometabolic visit, fasting plasma glucose (FPG) and HbA1c were measured as continuous variables and used as indicators of diabetes. Diabetes was defined as FPG >= 7.0 mmol/l^49^ or for HbA1c >= 48 mmol/mol (6.5%).^49^ Fasting insulin and FPG were used to estimate insulin resistance using the continuous Homeostatic Model Assessment (HOMA-IR) and binary indicator of HOMA-IR >=2.5.^50^

### Statistical analyses

Descriptive and comparison test statistics (independent t-tests and chi-squares) were used to examine differences by maternal HIV status on sociodemographic characteristics at the antenatal visit and the cardiometabolic outcomes at the 5-8 year child annual visits. We also used descriptive statistics (N’s, %) among women living with HIV to characterize their HIV treatment adherence and care.

To estimate associations between maternal HIV status and cardiometabolic health during pregnancy and separately at the cardiometabolic visit, which was equivalent to 5-8 years postpartum, we used confounder-adjusted multivariable linear regressions for continuous outcomes and log-binomial regressions for binary outcomes. For the models, maternal sociodemographic and behavioral factors that have known associations with maternal HIV status (maternal age, parity^51^) and cardiometabolic health (alcohol use, tobacco use, food insecurity) were controlled for. Psychosocial measures (alcohol and tobacco use, food insecurity) assessed at the closest prior time point to the study visit were used. BMI was utilized as a control variable for lipid, hypertension, and glucose metabolism outcomes but not for body composition outcomes. For the postpartum visit analyses, we also controlled for child age at cardiometabolic assessment and physical activity (METS).

Sub-analyses were conducted among women living with HIV during pregnancy (99% on ART) to examine associations between HIV treatment factors during pregnancy (timing of ART initiation, viral suppression, and ART regimen) and lipid profiles during pregnancy. Because these analyses are exploratory, p<0.05 was considered significant with no corrections for multiple comparisons. All data were analyzed using Stata 18.^52^

## Results

A total of 160 HIV negative women and 97 women living with HIV during pregnancy were included in the cardiometabolic sub-study (Table 1). Compared to HIV negative women, women living with HIV were significantly older and were less likely to be first time mothers.

**Table 1:**
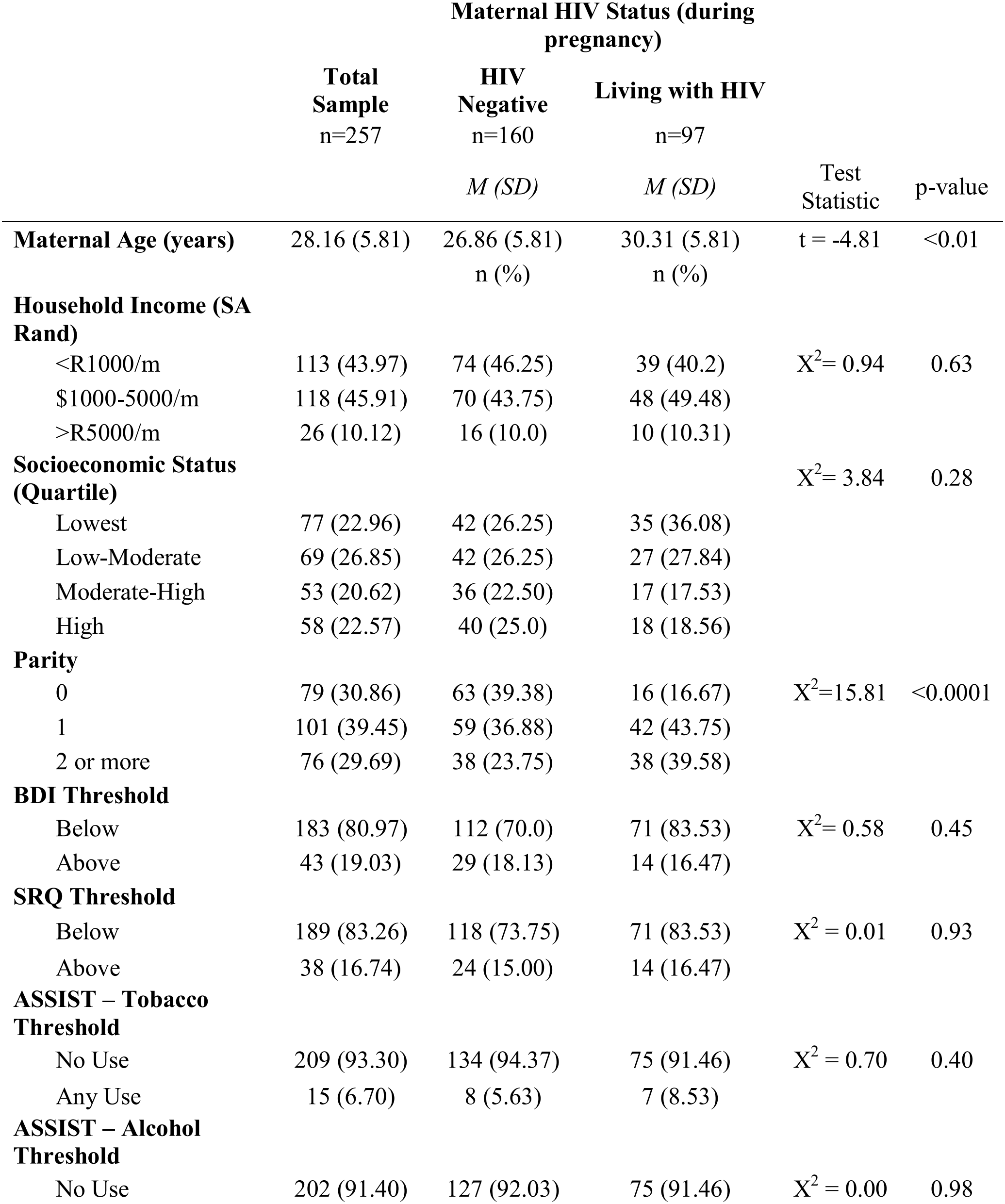
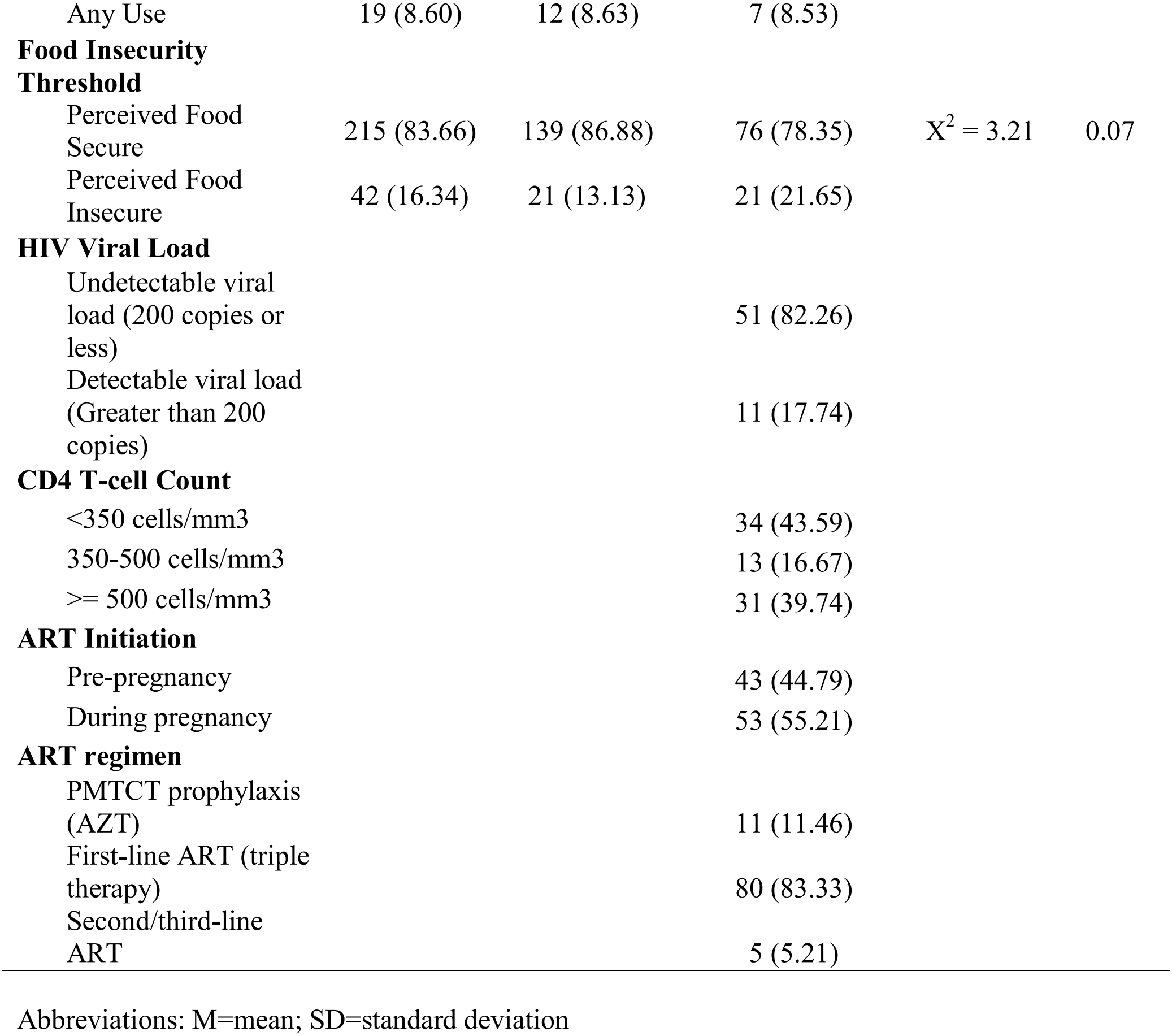
Sociodemographic characteristics at antenatal visit for women included in the cardiometabolic sub-study.

|  |  | **Maternal HIV Status (during pregnancy)** |  |  |  |
|  | **Total Sample** | **HIV Negative** | **Living with HIV** |  |  |
|  | n=257 | n=160 | n=97 |  |  |
|  |  | *M (SD)* | *M (SD)* | Test Statistic | p-value |
|---|---|---|---|---|---|
| **Maternal Age (years)** | 28.16 (5.81) | 26.86 (5.81) | 30.31 (5.81) | t = -4.81 | <0.01 |
|  |  | n (%) | n (%) |  |  |
| **Household Income (SA Rand)** |  |  |  |  |  |
| <R1000/m | 113 (43.97) | 74 (46.25) | 39 (40.2) | X<sup>2</sup>= 0.94 | 0.63 |
| \$1000-5000/m | 118 (45.91) | 70 (43.75) | 48 (49.48) |  |  |
| >R5000/m | 26 (10.12) | 16 (10.0) | 10 (10.31) |  |  |
| **Socioeconomic Status (Quartile)** |  |  |  | X<sup>2</sup>= 3.84 | 0.28 |
| Lowest | 77 (22.96) | 42 (26.25) | 35 (36.08) |  |  |
| Low-Moderate | 69 (26.85) | 42 (26.25) | 27 (27.84) |  |  |
| Moderate-High | 53 (20.62) | 36 (22.50) | 17 (17.53) |  |  |
| High | 58 (22.57) | 40 (25.0) | 18 (18.56) |  |  |
| **Parity** |  |  |  |  |  |
| 0 | 79 (30.86) | 63 (39.38) | 16 (16.67) | X<sup>2</sup>=15.81 | <0.0001 |
| 1 | 101 (39.45) | 59 (36.88) | 42 (43.75) |  |  |
| 2 or more | 76 (29.69) | 38 (23.75) | 38 (39.58) |  |  |
| **BDI Threshold** |  |  |  |  |  |
| Below | 183 (80.97) | 112 (70.0) | 71 (83.53) | X<sup>2</sup>= 0.58 | 0.45 |
| Above | 43 (19.03) | 29 (18.13) | 14 (16.47) |  |  |
| **SRQ Threshold** |  |  |  |  |  |
| Below | 189 (83.26) | 118 (73.75) | 71 (83.53) | X<sup>2</sup> = 0.01 | 0.93 |
| Above | 38 (16.74) | 24 (15.00) | 14 (16.47) |  |  |
| **ASSIST – Tobacco Threshold** |  |  |  |  |  |
| No Use | 209 (93.30) | 134 (94.37) | 75 (91.46) | X<sup>2</sup> = 0.70 | 0.40 |
| Any Use | 15 (6.70) | 8 (5.63) | 7 (8.53) |  |  |
| **ASSIST – Alcohol Threshold** |  |  |  |  |  |
| No Use | 202 (91.40) | 127 (92.03) | 75 (91.46) | X<sup>2</sup> = 0.00 | 0.98 |
| Any Use | 19 (8.60) | 12 (8.63) | 7 (8.53) |  |  |
| **Food Insecurity Threshold** |  |  |  |  |  |
| Perceived Food Secure | 215 (83.66) | 139 (86.88) | 76 (78.35) | X<sup>2</sup> = 3.21 | 0.07 |
| Perceived Food Insecure | 42 (16.34) | 21 (13.13) | 21 (21.65) |  |  |
| **HIV Viral Load** |  |  |  |  |  |
| Undetectable viral load (200 copies or less) |  |  | 51 (82.26) |  |  |
| Detectable viral load (Greater than 200 copies) |  |  | 11 (17.74) |  |  |
| **CD4 T-cell Count** |  |  |  |  |  |
| <350 cells/mm3 |  |  | 34 (43.59) |  |  |
| 350-500 cells/mm3 |  |  | 13 (16.67) |  |  |
| >= 500 cells/mm3 |  |  | 31 (39.74) |  |  |
| **ART Initiation** |  |  |  |  |  |
| Pre-pregnancy |  |  | 43 (44.79) |  |  |
| During pregnancy |  |  | 53 (55.21) |  |  |
| **ART regimen** |  |  |  |  |  |
| PMTCT prophylaxis (AZT) |  |  | 11 (11.46) |  |  |
| First-line ART (triple therapy) |  |  | 80 (83.33) |  |  |
| Second/third-line ART |  |  | 5 (5.21) |  |  |

Abbreviations: M=mean; SD=standard deviation

HIV negative women were slightly less likely to be food insecure than women living with HIV but this was not statistically significant (21% compared to 13%). HIV negative women and women living with HIV were similar in terms of socioeconomic status, depressive symptoms, psychological distress, alcohol use and tobacco use. Among the women living with HIV, most had well-controlled HIV infection during pregnancy, with 82% having undetectable viral loads. Nearly half (44%) initiated ART prior to pregnancy, with 99% on ART during pregnancy; most (83%) were prescribed efavirenz-based first line ART at the time (triple therapy).

Twelve women seroconverted to HIV positive between delivery and the cardiometabolic visit and are included in the women living with HIV group postpartum (Table 2). There were 4 women who reported being pregnant during the postpartum follow-up visit and were thus excluded from postpartum analyses. During pregnancy, HIV negative women were more likely to have higher total and LDL cholesterol than women living with HIV. However, these differences were not found at the postpartum assessment. Evidence of dyslipidemia was high among all women, during pregnancy (66%) and postpartum (74%).

**Table 2:** Cardiometabolic health during pregnancy and at follow-up (5-8 years postpartum)

|  |  | **Maternal HIV Status (during pregnancy)** |  |  |  |  | **Maternal HIV Status (at follow-up)** |  |  |  |
|  | **Total Sample** n=257 | **HIV Negative** n=160 | **Living with HIV** n=97 |  |  | **Total Sample** n=253 | **HIV Negative** n=144 | **Living with HIV** n=109 |  |  |
| **Lipid Outcomes** | *M(SD)/*n(%) | *M(SD)/*n(%) | *M(SD)/*n(%) | **Test Statistic** | **p value** | *M(SD)/*n(%) | *M(SD)/*n(%) | *M(SD)/*n(%) | **Test Statistic** | **p value** |
|---|---|---|---|---|---|---|---|---|---|---|
| **Total Cholesterol (mmol/L)** | *4.56 (1.06)* | *4.70 (1.06)* | *4.31 (1.02)* | t = 2.85 | 0.005 | *4.01 (0.86)* | *4.04 (0.81)* | *3.96 (0.91)* | t = 0.71 | 0.48 |
| **Normal** <5.2 mmol/L | 197 (78.49) | 114 (72.15) | 83 (89.25) | X<sup>2</sup> = 10.13 | 0.001 | 232 (92.80) | 130 (92.20) | 102 (93.58) | X<sup>2</sup> = 0.18 | 0.68 |
| **Abnormal** ≥5.2 mmol/L | 54 (21.51) | 44 (27.85) | 10 (10.75) |  |  | 18 (7.20) | 11 (7.80) | 7 (6.42) |  |  |
| **LDL (mmol/L)** | *2.30 (0.88)* | *2.41 (0.89)* | *2.11 (0.84)* | t = 2.59 | 0.01 | *2.28 (0.77)* | *2.35 (0.78)* | *2.18 (0.76)* | t = 1.76 | 0.08 |
| **Normal** <2.6 mmol/L | 170 (68.00) | 101 (63.92) | 69 (75.00) | X<sup>2</sup>=3.28 | 0.07 | 168 (67.47) | 93 (65.96) | 75 (69.44) | X<sup>2</sup> = 0.56 | 0.34 |
| **Abnormal** ≥2.6 mmol/L | 80 (32.00) | 57 (36.08) | 23 (25.00) |  |  | 81 (32.53) | 48 (34.04) | 33 (30.56) |  |  |
| **HDL (mmol/L)** | *1.57 (0.45)* | *1.61 (0.38)* | *1.51 (0.54)* | t = 1.73 | 0.08 | *1.28 (0.40)* | *1.27 (0.39)* | *1.30 (0.40)* | t = -0.67 | 0.50 |
| **Normal** ≥1.3 mmol/L | 181 (71.83) | 116 (72.96) | 65 (69.89) | X<sup>2</sup> = 1.27 | 0.60 | 91 (36.40) | 44 (31.21) | 47 (43.12) | X<sup>2</sup> = 3.77 | 0.052 |
| **Abnormal <**1.3 mmol/L | 71 (28.17) | 43 (27.04) | 28 (30.11) |  |  | 159 (63.60) | 97 (68.79) | 62 (56.88) |  |  |
| **Triglycerides (mmol/L)** | *1.51 (0.54)* | *1.49 (0.51)* | *1.55 (0.60)* | t = -0.88 | 0.38 | *0.96 (0.55)* | *0.91 (0.44)* | *1.03 (0.67)* | t = -1.61 | 0.11 |
| **Normal** <1.7 mmol/L | 173 (68.92) | 111 (70.25) | 62 (66.67) | X<sup>2</sup>=0.35 | 0.55 | 229 (91.60) | 129 (91.49) | 100 (91.74) | X<sup>2</sup>=0.01 | 0.94 |
| **Abnormal** ≥1.7 mmol/L | 78 (31.08) | 47 (29.75) | 31 (33.33) |  |  | 21 (8.40) | 12 (8.51) | 9 (8.26) |  |  |
| **Dyslipidemia (one or more abnormal lipid levels)** | 166 (65.87) | 108 (67.92) | 58 (62.37) | X<sup>2</sup> = 0.81 | 0.37 | 185 (74.00) | 107 (75.89) | 78 (71.56) | X<sup>2</sup> = 0.60 | 0.44 |
| **Cardiometabolic Outcomes** | *M(SD)/*n(%) | *M(SD)/*n(%) | *M(SD)/*n(%) | **Test Statistic** | **p value** | *M(SD)/*n(%) | *M(SD)/*n(%) | *M(SD)/*n(%) | **Test Statistic** | **p value** |
| **BMI (kg/m<sup>2</sup>)** |  |  |  |  |  | 32.20 (7.87) | *33.08 (7.51)* | 31.05 (8.21) | t =2.03 | 0.04 |
| **Underweight** (BMI<18.5) |  |  |  |  |  | 6 (2.40) | 2 (1.41) | 4 (3.70) | X<sup>2</sup> = 5.69 | 0.13 |
| **Healthy** (18.5 - 24.9) |  |  |  |  |  | 42 (16.80) | 19 (13.38) | 23 (21.30) |  |  |
| **Overweight** (25-29.9) |  |  |  |  |  | 56 (22.40) | 30 (21.13) | 26 (24.07) |  |  |
| **Obese/Severely Obese** (BMI>=30) |  |  |  |  |  | 146 (58.40) | 92 (64.08) | 55 (50.93) |  |  |
| **Obesity (kg/m<sup>2</sup>)** |  |  |  |  |  |  |  |  |  |  |
| Not Obese (BMI<30) |  |  |  |  |  | 104 (41.60) | 51 (35.92) | 53 (49.07) | X<sup>2</sup> = 4.37 | 0.04 |
| Obese (BMI 30 or greater) |  |  |  |  |  | 146 (58.40) | 91 (64.08) | 55 (50.93) |  |  |
| **Postpartum Waist Circumference (cm)** |  |  |  |  |  | *99.92 (16.12)* | *103.05 (16.65)* | *96.10 (14.70)* | t = 2.59 | 0.01 |
| **Body Fat (%)** |  |  |  |  |  | *39.29 (8.60)* | *40.34 (7.66)* | *37.90 (9.56)* | t = 2.21 | 0.03 |
| **Systolic Blood Pressure (SBP)** | *117.98 (0.76)* | *118.87 (11.89)* | *116.48 (12.19)* | t=1.52 | 0.13 | *120.29 (12.37)* | 120.96 (12.64) | 119.42 (12.02) | t = 0.97 | 0.33 |
| **Diastolic Blood Pressure (DBP)** | *69.71 (8.23)* | *70.55 (8.11)* | *68.28 (8.26)* | t=2.11 | 0.04 | 73.97 (8.98) | *74.37 (9.62)* | 73.45 (8.08) | t = 0.80 | 0.42 |
| **Hypertension** |  |  |  |  |  |  |  |  |  |  |
| Normal/Elevated BP | 242 (94.16) | 151 (94.38) | 91 (93.81) | X<sup>2</sup> = 0.03 | 0.85 | 172 (76.44) | 97 (74.05) | 75 (79.79) | X<sup>2</sup> = 1.00 | 0.32 |
| (Gestational) Hypertension | 15 (5.84) | 9 (5.62) | 6 (6.19) |  |  | 53 (23.56) | 34 (25.95) | 19 (20.21) |  |  |
| **Gestational Diabetes Mellitus** |  |  |  |  |  |  |  |  |  |  |
| No | 254 (98.83) | 159 (99.38) | 95 (97.94) | X<sup>2</sup>=1.08 | 0.30 |  |  |  |  |  |
| Yes | 3 (1.17) | 1 (0.62) | 2 (2.06) |  |  |  |  |  |  |  |
| **Fasting Plasma Glucose (FPG) mmol/L** |  |  |  |  |  | *4.69 (0.81)* | *4.74 (0.87)* | *4.62 (0.72)* | t = 1.15 | 0.25 |
| No Diabetes (<7.0 mmol/L) |  |  |  |  |  | 247 (98.41) | 139 (97.89) | 108 (99.08) | X<sup>2</sup> = 0.56 | 0.45 |
| Diabetes (>=7.0 mmol/L) |  |  |  |  |  | 4 (1.59) | 3 (2.11) | 1 (0.92) |  |  |
| **HbA1C (units)** |  |  |  |  |  | *5.60 (0.96)* | *5.56 (0.57)* | *5.65 (1.30)* | t = -0.68 | 0.49 |
| No Diabetes (<6.5%) |  |  |  |  |  | 241 (97.18) | 135 (96.43) | 106 (98.15) | X<sup>2</sup> = 0.66 | 0.42 |
| Diabetes (>= 6.5%) |  |  |  |  |  | 7 (2.82) | 5 (3.57) | 2 (1.85) |  |  |
| **Insulin Resistance HOMA-IR** |  |  |  |  |  | *1.53 (1.39)* | *1.68 (1.64)* | *1.33 (0.98)* | t = 1.91 | 0.06 |
| No insulin resistance |  |  |  |  |  | 199 (83.61) | 108 (81.20) | 91 (86.67) | X<sup>2</sup> = 1.28 | 0.26 |
| Insulin resistance |  |  |  |  |  | 39 (16.39) | 25 (18.80) | 14 (13.33) |  |  |

Abbreviations: M=mean; SD=standard deviation; t= independent samples t-test; X^2^= chi square

Overweight and obesity was common in our sample (22%, 58%, respectively) among all women postpartum, however, HIV negative women had significantly higher BMIs than women living with HIV (M=33.08, SD=7.51 versus M=31.05, SD=8.21, respectively). In the postpartum period HIV negative women had significantly higher body fat percentages and waist circumferences compared to women living with HIV. There was a high number of instances of hypertension and insulin resistance among HIV negative and women living with HIV (Hypertension = 25% and 20%, respectively; HOMA-IR≥2.5 =8% and 13%, respectively; non-significant differences).

In adjusted analyses (Table 3), total cholesterol and LDL cholesterol were significantly higher among HIV negative pregnant women (mean difference= -0.34, 95% CI [-0.64, -0.04], mean difference= -0.26, 95% CI [-0.50, -0.01], respectively), but these differences did not persist postpartum. In the postpartum period using adjusted analyses, waist circumference was significantly larger among HIV negative women compared to women living with HIV (mean difference=-8.05, 95% CI [-13.99, 2.11]). For all other cardiometabolic outcomes, there were no significant differences by maternal HIV status.

**Table 3:** Adjusted analyses of cardiometabolic outcomes among women living with and without HIV during pregnancy and 5-8 years postpartum.

|  | **Maternal HIV Status (during pregnancy)** |  |  | **Maternal HIV Status (at follow-up)** |  |  |
| **Cardiometabolic Outcomes** | **Mean Difference** | 95% CI | **p value** | **Mean Difference** | 95% CI | **p value** |
|---|---|---|---|---|---|---|
| **Total Cholesterol (mmol/L)** | -0.34 | (-0.64, -0.04) | 0.03 | -0.10 | (-0.36, 0.16) | 0.44 |
| **LDL (mmol/L)** | -0.26 | (-0.50, -0.01) | 0.05 | -0.19 | (-0.42, 0.04) | 0.11 |
| **HDL (mmol/L)** | -0.08 | (-0.20, 0.07) | 0.32 | 0.04 | (-0.07, 0.16) | 0.47 |
| **Triglycerides (mmol/L)** | 0.01 | (-0.16, 0.17) | 0.93 | 0.08 | (-0.09, 0.25) | 0.37 |
| **BMI (kg/m<sup>2</sup>)** |  |  |  | -1.86 | (-4.14, 0.42) | 0.11 |
| **Waist Circumference (cm)** |  |  |  | -8.05 | (-13.99, -2.11) | <0.01 |
| **Body Fat (%)** |  |  |  | -1.46 | (-3.94, 1.01) | 0.25 |
|  | **Mean Difference**/ RR | 95% CI | p value | **Mean Difference**/ RR | 95% CI | p value |
| (Gestational) Hypertension | 0.99 | (0.33, 2.96) | 0.99 | 0.74 | (0.46, 1.18) | 0.21 |
| **HbA1c** |  |  |  | 0.01 | (-0.19, 0.20) | 0.99 |
| Diabetes (>= 6.5%) |  |  |  | 0.42 | (0.08, 2.09) | 0.29 |
| **Fasting plasma glucose** |  |  |  | -0.10 | (-0.33, 0.13) | 0.40 |
| Diabetes (>=7.0 mmol/l) |  |  |  | 0.31 | (0.03, 3.46) | 0.34 |
| **Insulin Resistance** |  |  |  | -0.35 | (-0.76, 0.07) | 0.10 |
| HOMA-IR >= 2.5 |  |  |  | 0.80 | (0.43, 1.48) | 0.48 |

<sup>a</sup> adjusted for maternal age, pregnancy BMI, tobacco use during pregnancy, alcohol use during pregnancy, parity, and food insecurity.
<sup>b</sup> adjusted for maternal age, postpartum BMI, current tobacco use, current alcohol use, current food insecurity, parity, child age at follow-up, and physical activity
<sup>c</sup> adjusted for maternal age, current tobacco use, current alcohol use, current food insecurity, parity, child age at follow-up, and physical activity
<sup>d</sup> due to issues with convergence analysis is adjusted for only maternal age, postpartum BMI, parity, child age at follow-up, and physical activity
<sup>e</sup> due to issues with convergence analysis is adjusted for only maternal age, postpartum BMI, parity, child age at follow-up, and physical activity
Abbreviations: RR=risk ratio; CI=confidence interval

In sub-analyses of HIV treatment factors among pregnant women living with HIV, ART initiation during pregnancy was associated with higher triglycerides compared to initiating ART prior to pregnancy (Table 4). Viral suppression during pregnancy was significantly associated with higher total cholesterol and marginally associated with higher HDL cholesterol. Finally, being on a second- or third-line therapy regimen was associated with higher HDL cholesterol compared to mothers who were only on zidovudine (AZT) for PMTCT.

**Table 4:** Sub-analysis of associations between lipid profiles and HIV treatment factors among women living with HIV during pregnancy.

|  | **Total Cholesterol (mmol/L)** |  |  | **LDL (mmol/L)** |  |  | **HDL (mmol/L)** |  |  | **Triglycerides (mmol/L)** |  |  |
| **HIV treatment factors** | Mean Difference | 95% CI | **p value** | Mean Difference | 95% CI | **p value** | Mean Difference | 95% CI | **p value** | Mean Difference | 95% CI | **p value** |
|---|---|---|---|---|---|---|---|---|---|---|---|---|
| ART Initiation Timing |  |  |  |  |  |  |  |  |  |  |  |  |
| Prior to pregnancy | ref |  |  | ref |  |  | ref |  |  | ref |  |  |
| During pregnancy | 0.02 | (-0.46, 0.50) | 0.95 | 0.13 | (-0.25, 0.51) | 0.51 | -0.20 | (-0.50, 0.09) | 0.18 | 0.3 | (0.00, 0.62) | 0.05 |
| HIV Viral Suppression |  |  |  |  |  |  |  |  |  |  |  |  |
| Not virally suppressed (VL>=40 copies/mL) | ref |  |  | ref |  |  | ref |  |  | ref |  |  |
| Virally Suppressed (VL<40 copies/mL) | 0.67 | (0.03, 1.31) | 0.04 | 0.10 | (-0.42, 0.62) | 0.72 | 0.45 | (-0.02, 0.92) | 0.06 | 0.27 | (-0.12, 0.66) | 0.18 |
| ART regimen during pregnancy |  |  |  |  |  |  |  |  |  |  |  |  |
| AZT only | ref |  |  | ref |  |  | ref |  |  | ref |  |  |
| Triple therapy (first line) | -0.34 | (-1.03, 0.34) | 0.33 | -0.31 | (-0.86, 0.24) | 0.27 | 0.04 | (-0.34, 0.44) | 0.82 | -0.20 | (-0.66, 0.27) | 0.41 |
| Second/third line therapy | 0.77 | (-0.51, 2.04) | 0.33 | -0.65 | (-1.67, 0.36) | 0.21 | 1.40 | (0.68, 2.12) | <0.001 | -0.06 | (-0.92, 0.81) | 0.90 |

^all analyses control for maternal age, BMI during pregnancy, parity, tobacco use during pregnancy, alcohol use during pregnancy, and food insecurity
\*all analyses control for maternal age, BMI during pregnancy, parity, tobacco use during pregnancy, alcohol use during pregnancy, and food insecurity
Abbreviations: ART=antiretroviral therapy; VL=HIV viral load; AZT=zidovudine; CI=confidence interval;

## Discussion

In this study in a LMIC that followed women from pregnancy through5-8 years postpartum, women had very high prevalences of overweight/obesity and dyslipidemia of more than 70% for both. This is particularly concerning given these rates are even higher than prior reports in South Africa^5,6,53^ and is likely reflective of multiple factors including the on-going global nutrition transition, resultant changes to the gut microbiome, and changing behavioral factors.^54,55^ The prevalences of hypertension and insulin resistance were high but comparable to other studies conducted among women in South Africa.^56,57^ Finally, several HIV treatment factors during pregnancy were associated with varying patterns of lipid results among women living with HIV.

While all women had high rates of obesity, women who were HIV negative had comparatively greater BMI, adiposity and waist circumference 5-8 years postpartum. This is consistent with other studies in South Africa^58,59^ and could be due to a combination of disease factors, socioeconomic disadvantage, and engagement in care. ^58,60^ Given that these data are from the pre-dolutegravir (DTG) roll-out in South Africa and DTG’s known association with weight gain, great attention should be paid to changes in weight trajectories among women living with HIV going forward. Public health and primary care activities are needed to address the notably high levels of obesity and waist circumference that take into account the ongoing nutrition and non-communicable disease transitions occurring among South Africans.^54,55^

During pregnancy, women living with HIV had significantly lower total cholesterol and lower LDL cholesterol compared to HIV negative women but these differences did not persist in the postpartum period. Cholesterol increases during pregnancy as a normal physiological response to changing maternal hormones and fetal development needs,^61^ however, the impact of abnormal total cholesterol levels during pregnancy on maternal and fetal health long term is not fully understood.^61,62^ In our study, we found a moderated effect such that a greater proportion of HIV negative women experienced abnormal total cholesterol during pregnancy that resolved in the postpartum period compared to women living with HIV. The potential long-term impact of these differences on child outcomes stemming from the fetal environment are not known and should be explored longitudinally. Regardless, it is encouraging that maternal cholesterol differences by HIV status do not persist beyond the pregnancy period.

Finally, findings from our study suggest that there are some important differences in cardiometabolic biomarker outcomes during pregnancy among women living with HIV by HIV treatment regimen type, in line with existing literature.^21^ Additionally, to our knowledge, our study is the first to demonstrate that HIV viral suppression during pregnancy is significantly associated with higher total cholesterol,^28^ adding to the broader literature on the impact of ART on cardiometabolic biomarkers in general populations.^63,64^ This may be indicative of a “return to health” effect, such that women with suppressed viral loads are healthier and thus have more of an appetite compared to those who have unsupressed viral loads. We also found that second- or third-line therapy was associated with higher HDL cholesterol compared to mothers who were only on AZT for PMTCT. This is consistent with findings from another study in whichhigher rates of dyslipidemia among pregnant women on combination ART compared to AZT only regimens were found.^22^ Overall, our study supports and extends the literature that HIV and ART impact lipids and other cardiometabolic outcomes in pregnancy.

### Limitations

There are a few limitations of our study. Recruitment into this cohort occurred between 2012-2015, a time when the Western Cape government transitioned from AZT only for PMTCT to Option B+ with triple therapy as first line treatment.^44^ This variability in drug regimen during pregnancy allowed us to investigate the impact of ART regimen type on lipids. However, a limitation of this work is the inability to examine the association of newer drug regimens (e.g. dolutegravir) with cardiometabolic outcomes. The cardiometabolic follow-up visit occurred in 2020 when dolutegravir (DTG) was just beginning to be used in the Western Cape. Thus, at follow-up only 4 of our participants were on a DTG base regimen, precluding further analysis. However, given the persistent findings of the impact of DTG on obesity and metabolic syndrome,^65^ there is increasing importance to continue investigations into the long-term impacts of ART among postpartum women living with HIV.

Another limitation is the lack of pre-pregnancy or early pregnancy BMI measures because women were recruited in their second trimester of pregnancy . While BMI was collected in late pregnancy, this measure is confounded by the pregnancy and thus, we have opted to not include those measures here. Additionally, while we control for parity in the adjusted analyses and also excluded women who were pregnant at the follow-up assessment, the number of pregnancies between the index child and the cardiometabolic assessment may differ by HIV status and thus be an unmeasured confounder. Future studies should investigate these associations using a more robust longitudinal framework. Finally, our sample size for the ART treatment sub-analyses among women living with HIV is small and may have limited power to see more differences by these factors. These concerns are mitigated somewhat by our results consistency with the literature and the consistent long term follow-up of women.

## Conclusions

This study found a high rate of overweight/obesity and dyslipidemia amongst women 5 to 8 years postpartum of more than 70%. While we found significant differences in waist circumference postpartum and small differences in lipid profiles between women living without and with HIV during pregnancy, we did not see marked differences in many other CMD risk factors by HIV/ART status. However, there is concerning potential for an additive effect of high obesity and HIV prevalences together driving inflammation, which may elevate CMD in the future on a population level in South Africa. Future studies, particularly omics studies (e.g. metabolomics, lipidomics and genomics) that integrate large scale biomarker and clinical data, are needed to understand mechanisms of these complex biological processes.

## Data Availability

All data produced in the present study are available upon reasonable request to the authors.

## Acknowledgements

We are immensely grateful for the women who agreed to participate in this study. We would like like to acknowledge the efforts of the following individuals for their efforts in preparing the data for analysis: Rae MacGinty, Kirsty Brittain, and Alexandra (Yaya) Johnson.

